# Artificial Intelligence Diagnostic System of Musculoskeletal Traumas: Exploring Image Size and Data Volume

**DOI:** 10.64898/2026.12.07.26369848

**Authors:** Yogesh Dhameliya, Vassilis Cutsuridis

## Abstract

Huge pressure and work-overload in emergency departments (ED) necessitate an urgent need for computer aided diagnose systems working side-by-side with ED specialists to significantly reduce human errors and streamline clinical workflows for patients. The primary objective of this paper is to introduce an artificial intelligence diagnostic (AID) system consisting of 4 pretrained deep convolutional neural networks (CNNs) to extract features, 1 classifier and 1 cross-validation method applied to different size exemplar sets of various resolutions of augmented radiographic images of seven upper extremity body parts to recognize musculoskeletal traumas in binary and multiclass classification tasks. Application of the pretrained deep CNNs to all datasets showed that performance varied with dataset size, image dimension and classification task. In binary classification, MobileNetV3Large was the best model, whereas Xception was the worst one. In multi-class classification, MobileNetV3Large was the best performing one, whereas Xception and DenseNet201 were the worst ones. Comparison of the models’ performances to those of ED specialists showed models outperformed even experienced clinicians demonstrating our AID system can act as a diagnostic assistant to inexperienced and senior ED specialists for faster and more accurate diagnoses of bone fractures, thereby providing substantial improvements to patient care and treatment outcomes.

## 1 INTRODUCTION

Musculoskeletal traumas are the most common injury types nowadays, affecting more than 2.2 billion people worldwide and being responsible for 40 million emergency department visits annually (Tanzi et al., 2020; GBD 2019 Fracture Collaborators, 2021). While such traumas are more frequent in elders due to osteoporosis, younger people are also affected limiting in both groups their mobility and dexterity. X-ray imaging is widely used to assess bone injuries. Misdiagnosing musculoskeletal traumas from x-rays or any other radiology examination is a widespread phenomenon directly connected to human factors and imaging quality. These errors have serious consequences in patients’ care and treatment often leading to long-term disabilities. While x-ray imaging quality steadily improves, human errors in bone fracture detection and diagnosis remain today an unsolved problem. Common factors leading these errors include timing, fatigue, and level of experience of the radiologist. A study has shown that the radiologist’s performance to correctly detect bone fractures in images is worse at the end of the workday than in its beginning (Hallas & Ellingsen, 2006). Another study has shown interpretation error rates (47 percent error compared to 20 percent in the control group) peaks between 8 pm and 2 am when fatigue takes over (Krupinski et al., 2010). Another problem is the large percentage of young and inexperienced ER specialists, who usually require assistance from more senior specialists to make a final diagnosis. On the other hand, when every radiographic examination needs to be assessed by 2-3 or more specialists, that has a negative effect on the speed and quality of the diagnosis.

AID systems can overcome these clinical radiology challenges and accurately detect bone fractures on different parts of the human body, thus reducing the workload of ER specialists (Atitallah et al., 2026; Alzubaidi et al., 2024). Recent advances in deep learning (DL) and computer vision (CV) have been very successful in bone fracture recognition and detection (Kandel & Castelli, 2021; Kim & MacKinnon, 2018; Kandel et al., 2020; Lindsey et al., 2018; Raipurkar et al., 2017; Reddy & Cutsuridis, 2023; Jones et al., 2020; Thangavel & Venkatesan, 2025; Szlachta-Gubernat et al., 2026; Gatineau et al., 2026). However, these systems to achieve their very impressive performances required extensive training on very big (several thousands or millions) high-resolution medical images. In our study, we circumvented these computational demanding challenges and examined the performances of four pretrained deep CNNs (ResNet152, DenseNet201, MobileNetV3Large, Xception) against different dataset sizes (small, medium, large) of different radiographic image sizes (71px, 128px, 256px) of bone fractures from different upper extremity body parts (elbow, finger, hand, humerus, forearm, wrist, shoulder) in two classification tasks (binary and multi-class). Our study provided answers to the following important questions:

- How image dimensions and data volume affects the diagnostic power of an AID system?
- Can an AID outperform novice and/or expert clinical radiologists?

The remainder of this article is organized as follows: Section “Materials and Methods” describes in detail the dataset we sampled from and every step of the algorithmic pipeline used including data sampling, image preprocessing, model selection, training and testing, hyperparameter tuning, and performance evaluation. Section “Results” describes comprehensive experiments used to evaluate the performances of the models tested. Section “Discussion” discusses the results our AID system under the prism of clinical radiology and artificial intelligence. Section “Conclusion” concludes the paper.

## 2 METHODOLOGY

### 2.1 The dataset

MURA is a dataset of 40,561 multi-view musculoskeletal radiographic images from 14,863 studies of 12,173 patients (Rajpurkar et al., 2017). Each image is from one of seven upper extremity categories: elbow, finger, forearm, hand, humerus, shoulder, and wrist (see Fig. 1). All images were manually annotated as normal or abnormal by board-certified radiologists from the Stanford Hospital. All images varied in resolution (W: 89-512 pixels; H: 132-512 pixels) and in aspect ratios.

**Figure 1.**
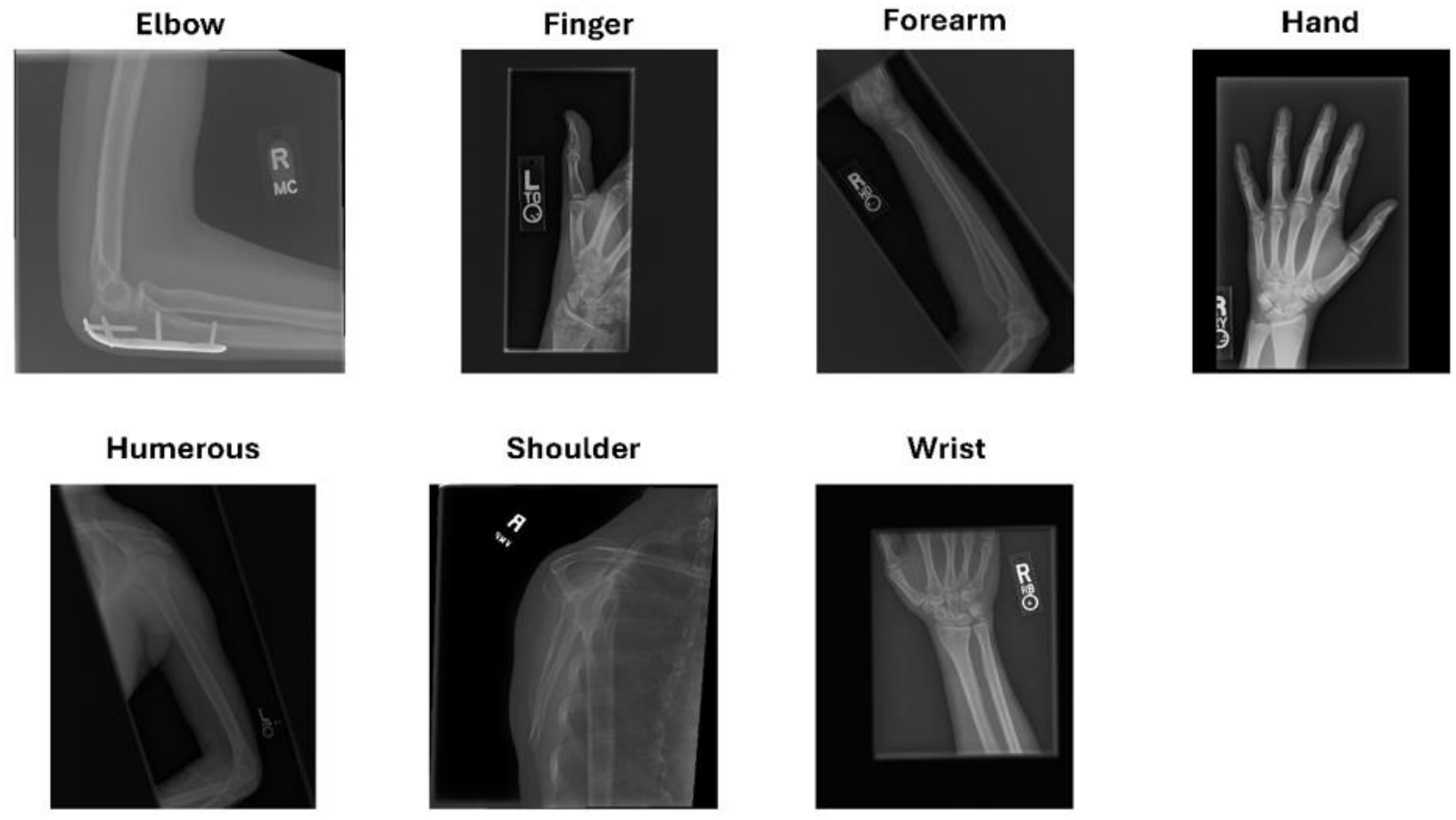
Image examples of an abnormal elbow with operative plate and screw fixation, a fractured finger, an abnormal forearm, a normal hand, humerus, shoulder and wrist.

### 2.2 Algorithmic pipeline

Our algorithmic pipeline is depicted in Figure 2.

**Figure 2.**
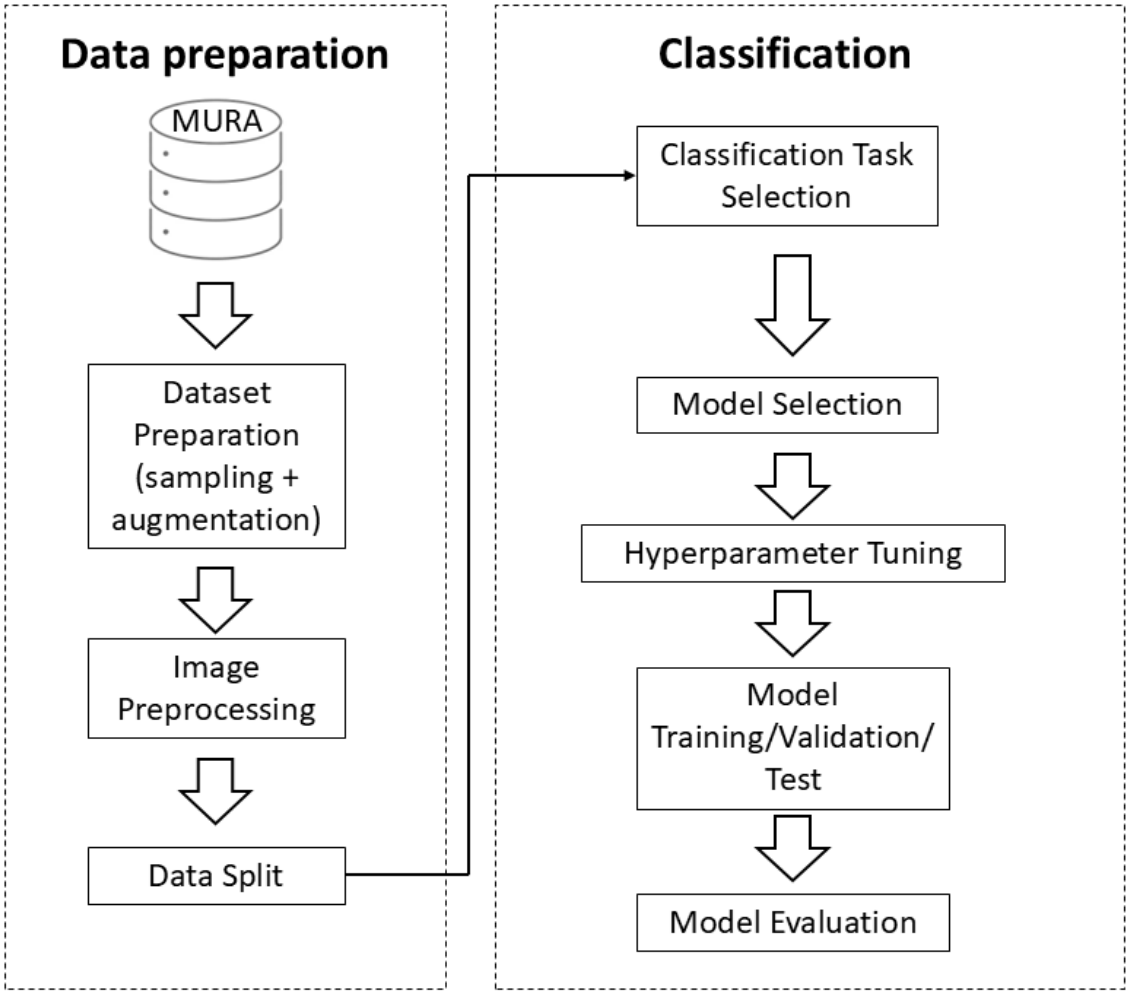
Algorithmic pipeline in both binary and multiclass bone fracture classification tasks.

#### 2.2.1 Data sampling and image preprocessing

To avoid data bias, we randomly sampled from the MURA dataset (40,561 images) 5600 high-resolution images (2800 normal images, 2800 abnormal images, 400 images per each upper extremity bone, 7 upper extremity bones), which formed our balanced large dataset. Our large dataset was further sub-divided into the balanced medium dataset (2800 images in total, 1400 normal, 1400 abnormal, 200 images per body part, 7 body parts) and the balanced small dataset (1400 images in total, 700 normal, 700 abnormal, 100 images per body part, 7 body parts). All images were then resized to three dimensions: 256-by-256, 128-by-128, and 71-by-71 pixels. All image dimensions from all datasets were then converted from RGB to BGR and their pixel values were normalized between 0 and 1. One hot-encoding was used to convert the image labels to binary vectors.

#### 2.2.2 Model selection, data split and hyperparameter tuning

We selected four pretrained CNNs: ResNet152 (He et al., 2015), DenseNet201 (Huang et al., 2018), MobileNetV3Large (Howard et al., 2019), and Xception (Chollet, 2017) to be examined against our nine datasets (small – 71px, small −128px, small – 256px, medium – 71px, medium – 128px, medium – 256px, large – 71px, large – 128px, large – 256px) in a binary and a multi-class classification task. In binary classification task we classified fractured from non-fractured bones. In the multi-class classification task, we classified seven upper extremity fractured bones: elbow, finger, forearm, hand, humerus, shoulder, and wrist. Adam optimizer was used in all the experiments in all tasks. Binary cross entropy was used as the loss function in the binary classification and categorical cross entropy in the multiclass classification task. An early stopping criterion of 40 epochs was used to stop the models with transfer learning if no updates happened to the validation score. The batch size of 32 was selected, and each dataset was split into a training set (90%) and a validation test set (10%) for both classification tasks.

A stratified 10-fold cross validation was used to preserve the percentages of samples of each fold. *GridSearchCV* was used to find the optimum parameters of each model. Augmentation techniques (sheer, zoom, horizontal flips) were used to increase the training dataset’s size and make the network more robust against overfitting.

#### 2.2.3 Performance evaluation metrics

To assess the performance of the deep CNNs, we used the following performance evaluation metrics: accuracy, precision, recall and F1-score. These metrics provided a comprehensive evaluation of the models’ performance, considering both their ability to correctly identify fractures (sensitivity) and their ability to correctly identify non-fractures (specificity). They are particularly relevant given our datasets are balanced across all classes, ensuring each metric provided an accurate reflection of the models’ capabilities.

Before diving into the explanation and mathematical description of these metrics, we provide below fundamental concepts of true positives, false positives, true negatives, and false negatives, as they form the basis of our evaluation metrics.

##### True Positives (TP)

Are cases where the model correctly identifies a positive instance. In the context of fracture detection, a true positive occurs when the model correctly predicts the presence of a fracture in a radiographic image that actually has a fracture. True positives are essential for evaluating the model’s ability to detect actual cases of the condition under study (Parikh et al., 2008).

##### False Positives (FP)

Occur when the model incorrectly identifies a positive instance. For fracture detection, this would mean that the model predicts a fracture in a radiographic image where no fracture is present. False positives are particularly concerning in medical diagnostics, as they can lead to unnecessary treatments, and patient anxiety. Understanding false positives helps in assessing the specificity of the model (Altman & Bland, 1994).

##### True Negatives (TN)

Are cases where the model correctly identifies a negative instance. In this scenario, the model accurately predicts the absence of a fracture in a radiographic image that is indeed free of fractures. True negatives are critical for ensuring that healthy patients are not subjected to unnecessary interventions. The rate of true negatives contributes to the overall accuracy and specificity of the model (Parikh et al., 2008).

##### False Negatives (FN)

False negatives occur when the model incorrectly identifies a negative instance. In fracture detection, this would mean that the model fails to detect a fracture in an image where a fracture is actually present. False negatives are particularly dangerous in medical diagnostics, as they can result in missed diagnoses and delayed treatments, potentially leading to worse patient outcomes. The false-negative rate is vital for understanding the sensitivity of the model (Altman & Bland, 1994).

##### Accuracy

This refers to the proportion of correct predictions (both true positives and true negatives) out of the total predictions made by the model. It is calculated as:

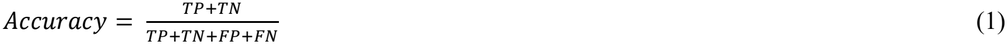

In a balanced dataset like in our study, accuracy provides a measure of how often our model correctly predicts the presence of a fracture in an image. However, while accuracy is a useful overall metric, it does not differentiate between the types of errors the model might make (i.e., false positives versus false negatives). Therefore, it is important to consider accuracy alongside other metrics that provide more nuanced insights (Powers, 2011).

##### Precision

Precision, also known as the positive predictive value, measures the proportion of true positive predictions out of all positive predictions made by the model. It is calculated as:

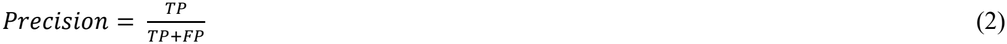

Precision is crucial in medical diagnostics, where false positives can lead to unnecessary treatments, patient anxiety, and increased healthcare costs. A high precision score indicates that when the model predicts a fracture, it is likely correct. This metric is particularly valuable in ensuring that the model does not over-diagnose fractures, thereby minimizing the risk of false positives (Saito & Rehmsmeier, 2015).

##### Recall

Recall, also known as sensitivity or true positive rate, measures the proportion of actual positive cases (fractures) that the model correctly identifies. It is calculated as:

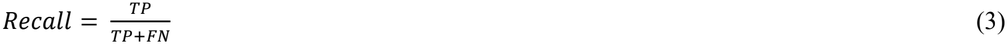

In medical diagnostics, recall is critical because missing a true positive case (a false negative) can have severe consequences, such as delayed treatment or incorrect diagnosis. High recall ensures that the model is effectively identifying as many true fractures as possible, which is essential in a clinical setting where the priority is to minimize the risk of overlooking a fracture. A model with high recall will have fewer false negatives, making it more reliable in detecting fractures (Powers, 2011).

##### F1-score

Is the harmonic mean of precision and recall, providing a balance between the two. It is particularly useful in scenarios where there is a need to balance the importance of precision and recall, especially when dealing with imbalanced datasets. The F1-score is calculated as:

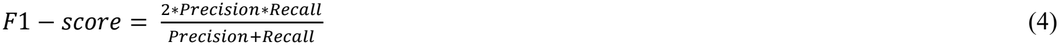

The F1-score ranges from 0 to 1, with a score closer to 1 indicating best performance. This metric is especially relevant in medical imaging, where both high precision and high recall are crucial for reliable diagnostic outcomes. The F1-score ensures that the model is not only accurate in its positive predictions but also comprehensive in identifying all true positive cases (Chicco & Jurman, 2020).

## 3 RESULTS

Our analysis started from randomly sampling the MURA dataset to construct the three different dataset sizes (small, medium, large) used in both binary and multi-class classification tasks. We resized the images to three different dimensions: 256-by-256, 128-by-128, and 71-by-71. All images were then normalized between 0 and 1. One hot-encoding was used to convert the image labels to binary vectors.

### 3.1 Pre-trained models in the binary classification task

In these simulations the deep CNNs (ResNet152, DenseNet201, MobileNetV3Large, Xception) were pretrained with the ImageNet (a dataset of over 1.5M non-medical images) (Russakovsky et al., 2015). The data in each of the nine datasets (small – 71px, small −128px, small – 256px, medium – 71px, medium – 128px, medium – 256px, large – 71px, large – 128px, large – 256px) were split into 90(training/validation):10(testing) with a stratified 10-fold cross-validation to overcome overfitting. GridSearchCV was used to obtain the optimum hyperparameter values. Augmentation techniques (sheer, zoom, horizontal flips) were used to increase the training dataset’s size and make the network more robust against overfitting.

In the binary classification task (see Fig. 3) in all dataset sizes (small, medium, large), test accuracy improved as image size increased (71px → 256px). MobileNetV3Large has the best performance in all three datasets (small, medium, large) when image dimension was 256-by-256 (Small dataset: Test accuracy = 0.9810, Precision = 0.9859, Recall = 0.9767, F1 = 0.9813; Medium dataset: Test accuracy = 0.9829, Precision = 0.9860, Recall = 0.9796, F1 = 0.9828; Large dataset: Test accuracy = 0.9879, Precision = 0.9907, Recall = 0.9857, F1 = 0.9880). The model with the worst performance in the large and medium datasets was ResNet152 (Large dataset: Test accuracy = 0.77, Precision = 0.777, Recall = 0.7635, F1 = 0.7702; Medium dataset: Test accuracy = 0.74, Precision = 0.7475, Recall = 0.7358, F1 = 0.7417). The model with the worst performance in the small dataset was Xception (Test accuracy = 0.8476, Precision = 0.8756, Recall = 0.8186, F1 = 0.8462). Increasing the dataset volume did not significantly improve the test accuracy of the best performing model, namely the MobileNetV3Large (0.9810 (small) → 0.9879 (large)). The test accuracy of MobileNetV3Large was worse by less than 2% (0.9429 (small) → 0.9238 (large)) as the dataset size increased when the image resolution was 71-by-71 pixels.

**Figure 3.**
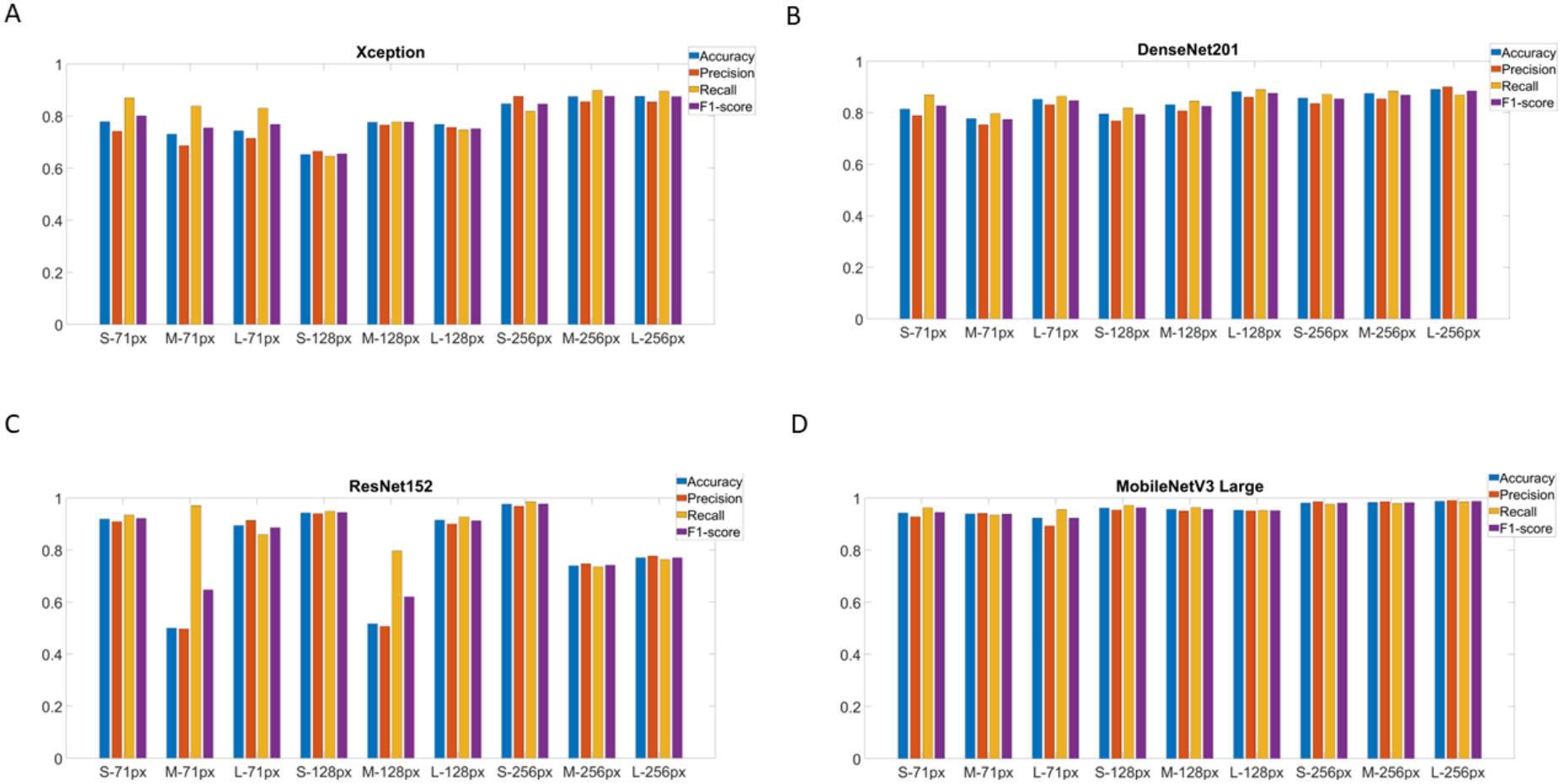
Test accuracy (blue), precision (red), recall (yellow) and purple (F1-score) of Xception (A), DenseNet201 (B), ResNet152 (C), and MobileNetV3 Large (D) in the binary classification task (abnormality classification). S-71px: small dataset of 71-by-71 pixel images; S-128px: small dataset of 128-by-128 pixel images; S-256px: small dataset of 256-by-256 pixel images; M-71px: medium dataset of 71-by-71 pixel images; M-128px: medium dataset of 128-by-128 pixel images; M-256px: medium dataset of 256-by-256 pixel images; L-71px: large dataset of 71-by-71 pixel images; L-128px: large dataset of 128-by-128 pixel images; L-256px: large dataset of 256-by-256 pixel images.

### 3.2 Pre-trained models in the muli-class classification task

As in the previous task, in the multi-class classification task (see Fig. 4) in all datasets (small, medium, large), test accuracy improved as image dimensions increased (71px → 256px). In the large dataset when the image dimensions were 256px, the best performing model was the MobileNetV3Large (Test accuracy = 0.9976, Precision = 0.9976, Recall = 0.9976, F1-score = 0.9976). The worst performing model was Xception (Test accuracy = 0.9654, Precision = 0.9677, Recall = 0.9654, F1-score = 0.9665). When the image dimension was 128px, the best performing models were ResNet152 and MobileNetV3Large (*ResNet152*: Test accuracy = 0.9950, Precision = 0.9951, Recall = 0.9950, F1-score = 0.9950; *MobileNetV3Large*: Test accuracy = 0.9946, Precision = 0.9946, Recall = 0.9946, F1-score = 0.9946), while the worst performing one was again Xception (Test accuracy = 0.9643, Precision = 0.9657, Recall = 0.9643, F1-score = 0.9646). At 71px, the model with the best performance was ResNet152 (Test accuracy = 0.9910, Precision = 0.9911, Recall = 0.9910, F1-score = 0.9911) and the model with the worst performance was DenseNet201 (Test accuracy = 0.8876, Precision = 0.8919; Recall = 0.8775, F1-score = 0.8836).

**Figure 4.**
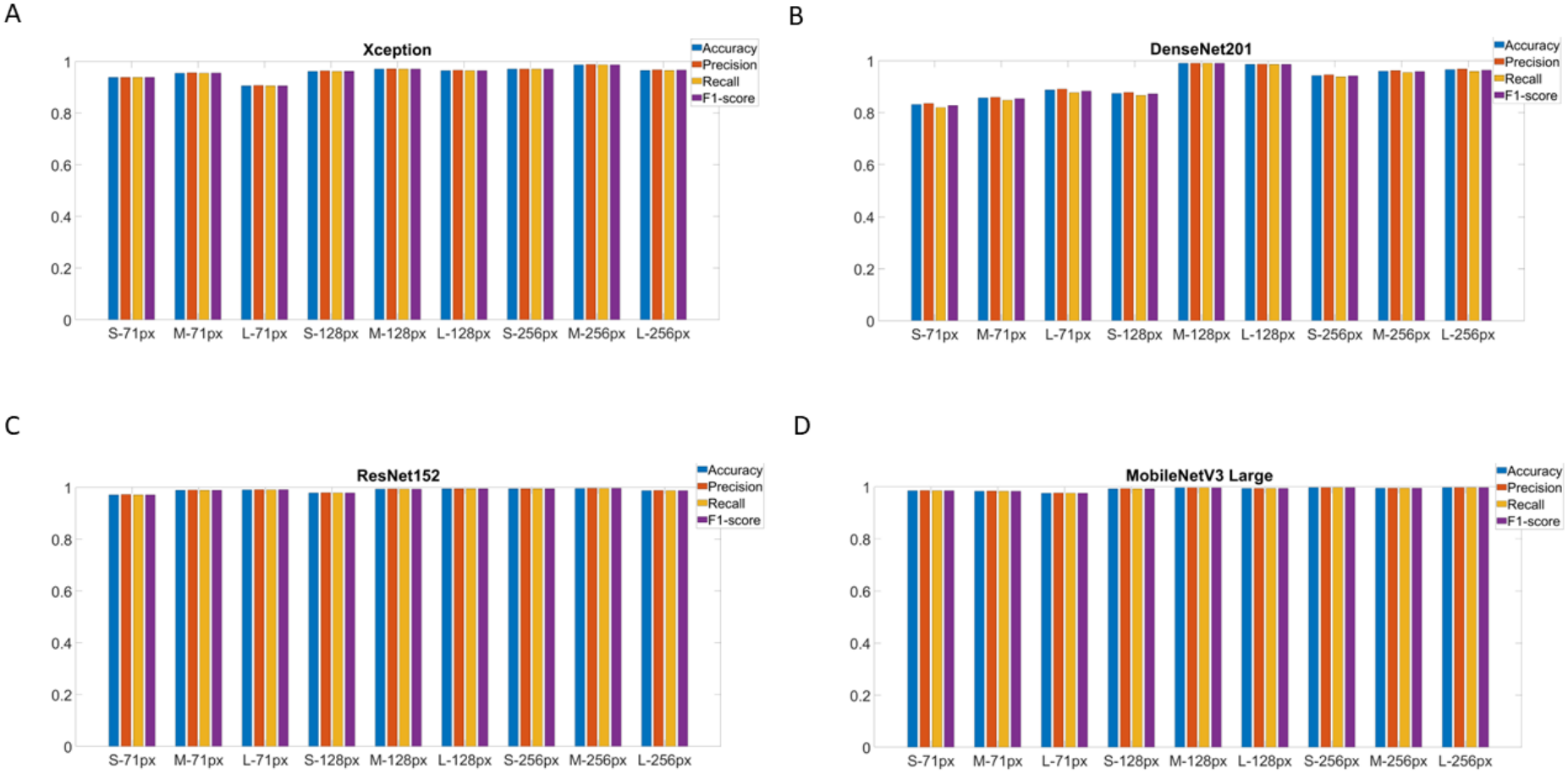
Test accuracy (blue), precision (red), recall (yellow) and purple (F1-score) of Xception (A), DenseNet201 (B), ResNet152 (C), and MobileNetV3 Large (D) in the multi-class classification task (abnormal body part classification). S-71px: small dataset of 71-by-71 pixel images; S-128px: small dataset of 128-by-128 pixel images; S-256px: small dataset of 256-by-256 pixel images; M-71px: medium dataset of 71-by-71 pixel images; M-128px: medium dataset of 128-by-128 pixel images; M-256px: medium dataset of 256-by-256 pixel images; L-71px: large dataset of 71-by-71 pixel images; L-128px: large dataset of 128-by-128 pixel images; L-256px: large dataset of 256-by-256 pixel images.

In the medium-size dataset at resolution 256px the best performing models were ResNet152 and MobileNetV3Large (*ResNet152*: Test accuracy = 0.9962, Precision = 0.9964, Recall = 0.9962, F1-score = 0.9963; *MobileNetV3Large*: Test accuracy = 0.9952, Precision = 0.9953, Recall = 0.9952, F1-score = 0.9952) and the worst performing one was DenseNet201 (Test accuracy = 0.96, Precision = 0.9624, Recall = 0.9548, F1-score = 0.9586). At 128px the model with the best performance was MobileNetV3Large (Test accuracy = 0.9964, Precision = 0.9964, Recall = 0.9964, F1-score = 0.9964) and the one with the worst performance was Xception (Test accuracy = 0.9702, Precision = 0.9713, Recall = 0.9702, F1-score = 0.9703). At 71px ResNet152 performed the best (Test accuracy = 0.9895, Precision = 0.9896, Recall = 0.9895, F1-score = 0.9895), while DenseNet201 performed the worst (Test accuracy = 0.8571, Precision = 0.8598, Recall = 0.8486, F1-score = 0.8542).

In the small dataset at 256px image dimension the model with the best performance was MobileNetV3Large (Test accuracy = 0.9976, Precision = 0.9977, Recall = 0.9976, F1-score = 0.9976), while the model with the worst performance was DenseNet201 (Test accuracy = 0.9429, Precision = 0.9457, Recall = 0.9384, F1-score = 0.9420). At 128px MobileNetV3Large performed best (Test accuracy = 0.9929, Precision = 0.9933, Recall = 0.9929, F1-score = 0.9929), while DenseNet201 performed worst (Test accuracy = 0.8745, Precision = 0.8783, Recall = 0.8672, F1-score = 0.8727). At 71px, MobileNetV3Large had the best performance (Test accuracy = 0.9857, Precision = 0.9861, Recall = 0.9857, F1-score = 0.9858), while DenseNet201 had the worst one (Test accuracy = 0.8321, Precision = 0.8357, Recall = 0.8202, F1-score = 0.8280).

## 4 DISCUSSION

In this study we developed an AI diagnostic system for accurate classification of musculoskeletal traumas (bone fractures) by employing 4 deep CNNs with transfer learning to extract features, 1 classifier and 1 cross-validation method applied to different dataset sizes of various dimensions of augmented radiographic images of seven upper extremity body parts. We provided answers to the following two important questions: (1) “how image dimensions and data volume affect the diagnostic power of an AID system”, and (2) “can an AID system outperform a clinical radiology expert”.

We found that the performance (accuracy, precision, recall and F1-score) of our best and worst performing CNNs with transfer learning (MobileNetV3Large and Xception) improved as the image dimensions increased (71px −> 256px) in both classification tasks. However, data volume increases (small dataset −> large dataset) had minimal effect on their performance in both binary and multi-class classification tasks.

Finding the optimal image dimensions at detecting abnormalities in medical images using CNNs has been sparsely investigated (Sabotke and Spieler, 2020; Thambawita et al., 2021; Haque et al., 2023). In one study, Sabottke and Spieler (2020) using CNNs (ResNet34 and DenseNet121) classified 100,000 chest radiographs at image dimensions ranging from 32×32 pixels to 600×600 pixels. They found that the performances of the models plateau at dimensions between 256×256 and 320×320 pixels. However, classification of more subtle radiological findings such as lung nodules and emphysyma was better at higher image dimensions (between 448×448 and 512×512 pixels). Haque et al. (2023) reported that while some clinical fundings are more reliably labelled using high resolutions, many other findings are actually labelled better using downscaled inputs. In contrast, Thambawita and colleagues (2021) observed increased performance with higher image resolutions under all investigated experimental conditions. Our study’s image dimensions findings aligned best with the Sabottke and Spieler (2020) study, which showed that the task of identifying high-level features of objects (e.g. bones) can be easily discerned at lower image dimensions. Using images with smaller dimensions has been shown to lead to increased generalizability or less overfitting of CNNs that focus on important high-level features (e.g. bones) (Lakhani, 2020).

Equally the impact of dataset size on the performance of deep learning models in the medical domain has not received adequate consideration. In (Althnian et al., 2021), the only study we have found exploring this issue, an experimental methodology was devised, where datasets of varying sizes were grouped into two groups: small datasets and large datasets. Three small datasets randomly using sampling without replacement from each large dataset. The goal was to examine the impact of reducing the size of the same dataset on the classification performance. Their results revealed reveal that constructing a dataset that is well representative of the original distribution, despite the size, is more important than and when choosing a classification model. The overall performance of classifiers depends on the extent to which the dataset represents the original distribution rather than its size. In our study we employed the same approach to (Althnian et al., 2021) where a large dataset (5600 images) of radiographic images of bones (normal and fractured) was sampled from the MURA dataset (> 40,000 images). Our small and medium datasets were then sampled from the large dataset. MobileNetV3Large achieved the same accuracy in all three datasets in all three image dimensions in both tasks. That confirms the finding of (Althnian et al., 2021) where the overall performance of a classifier depends on the extent to which a dataset represents the original distribution than its size.

In the Rajpurkar et al. (2017) study three expert radiologists with an average of 8.83 years (ranging between 2-25 years) of experience were trained with 36,808 320px images of 11,184 patients from 13,457 studies) and tested against 556 320px images of 206 patients from 207 studies. Their average performance was 75.73% (accuracy) (see Table 1). Our CNNs were trained and tested with smaller volume datasets and smaller dimension images and still outperformed all three expert radiologists (see Table 1).

**Table 1.** Average performance (test accuracy) of three expert radiologists tested against 556 320×320 radiographic images of musculoskeletal extremities (Rajpurkar et al., 2017) and our four deep CNNs (ResNet152, DenseNet201, MobileNetV3Large and Xception) models with transfer learning against three different size (small, medium, large) datasets and three different image resolutions (71px, 128px, 256px) in the multi-class classification task.

|  |  | **Xception** | **ResNet152** | **DenseNet201** | **MobileNetV3Large** | **Radiologist 1** | **Radiologist 2** | **Radiologist 3** |
|---|---|---|---|---|---|---|---|---|
| **Small dataset** | **71px** | 0.9381 | 0.9714 | 0.8321 | 0.9857 | 0.731<br>(0.726-0.735) | 0.763<br>(0.759-0.767) | 0.778<br>(0.774-0.782) |
|  | **128px** | 0.9619 | 0.9786 | 0.8745 | 0.9929 |  |  |  |
|  | **256px** | 0.9707 | 0.9952 | 0.9429 | 0.9976 |  |  |  |
| **Medium dataset** | **71px** | 0.9550 | 0.9895 | 0.8571 | 0.9833 |  |  |  |
|  | **128px** | 0.9702 | 0.9940 | 0.9905 | 0.9964 |  |  |  |
|  | **256px** | 0.9870 | 0.9962 | 0.9600 | 0.9952 |  |  |  |
| **Large dataset** | **71px** | 0.9056 | 0.9910 | 0.8876 | 0.9756 |  |  |  |
|  | **128px** | 0.9643 | 0.9950 | 0.9863 | 0.9946 |  |  |  |
|  | **256px** | 0.9654 | 0.9877 | 0.9660 | 0.9976 |  |  |  |

## 5 CONCLUSION

Overall, our study demonstrates that our AI diagnostic system trained with smaller medical image dimensions and smaller volume datasets can improve bone fracture classification accuracy and speed, paving the way for its broader implementation in healthcare.

## Data Availability

All data produced in the present work are contained in the manuscript

https://stanfordmlgroup.github.io/competitions/mura/

## ACKNOWLEDGEMENTS

- **Conflicts of Interest:** The authors have no conflicts of interest or competing interests to declare in the context of this paper.
- **Financial and other Support:** No funding was received for the work reported here.
- **Data Sharing:** The dataset analyzed in the current study is available at https://stanfordmlgroup.github.io/competitions/mura/.
- **AI Tools:** No AI tools were used.

